# Hourly Foundation-Model Scoring of Continuous Electroencephalography after Cardiac Arrest: Level, Not Trajectory, Carries Prognostic Information

**DOI:** 10.64898/2026.12.16.26370693

**Authors:** Peng Chan Huang

## Abstract

**Objective:** To determine whether the hour-by-hour course of an electroencephalographic risk score derived from a frozen brain foundation model adds prognostic information after cardiac arrest beyond a static summary of the same continuous recordings.

**Methods:** We analysed 1,020 comatose adults in the International Cardiac Arrest Research database (development 714, test 306). Every recording hour was embedded with the Universal Brain Model without fine-tuning and converted into a risk score, from which 11 trajectory features were derived. The primary endpoint, in a plan frozen before features were computed, was the test-set area under the receiver operating characteristic curve at 72 hours with versus without the trajectory, both models including the mean embedding and clinical variables. Post hoc analyses separated the level of the score from its course.

**Results:** Poor outcome occurred in 202 of 306 test patients. Adding the trajectory increased the area under the curve from 0.866 to 0.895 (difference 0.029, 95% confidence interval 0.012– 0.046). Post hoc, the mean hourly score alone reached 0.921, matching all trajectory features (0.918); slopes, variability and timing added nothing. The static comparator was weaker than a previously reported static model in the same patients (0.893). False-positive rates of 5% or less were reached from 18 hours, not earlier with the trajectory. Of 367 patients whose score indicated poor outcome throughout the first day, 37 had a good outcome.

**Interpretation:** Scoring each recording hour and averaging the scores, rather than modelling their course, carried the prognostic information. These models are research tools and should not inform withdrawal of treatment.

**Summary for Social Media If Published:** *Twitter/X handle:* none

*What is the current knowledge on the topic?:* Continuous EEG after cardiac arrest predicts poor outcome, and changes in EEG over time are thought to add prognostic information.

*What question did this study answer?:* Does the hour-by-hour course of a foundation-model EEG risk score add information beyond a summary of the same recordings?

*What does this study add to our knowledge?:* In 1,020 patients, scoring every recording hour and averaging the scores predicted outcome well; slopes and variability over time added nothing.

*How might this potentially impact on the practice of neurology?:* Hourly scoring may be a simpler target for future tools, but no model was reliable before 18 hours and one in ten patients with an unfavourable first-day score had a good outcome.

*Post:* After cardiac arrest, averaging an hourly AI score of continuous EEG predicted outcome as well as modelling its course; 1 in 10 with a poor first-day score recovered.

## Introduction

About half of patients resuscitated from cardiac arrest remain comatose for days, and most deaths in this group follow withdrawal of life-sustaining treatment for a presumed poor neurological prognosis.^1,2^ Electroencephalography (EEG) is central to multimodal prognostication,^3,4^ and continuous recordings make it possible to follow the injured brain hour by hour rather than at a single time point. Recovery after hypoxic-ischemic injury is a process: continuity returns over hours in patients who recover and fails to return in those who do not,^5,6^ the prognostic meaning of quantitative features changes with time since the arrest,^7^ and trajectories of the suppression ratio separate patient groups better than single measurements.^8^ Delayed recovery is a particular concern, because 10–22% of comatose survivors awaken more than 72 hours after the arrest or after rewarming,^2,9–11^ and early pessimistic findings may lead to premature withdrawal of treatment.

Foundation models pretrained on very large collections of brain recordings provide general-purpose representations that can be reused without task-specific training.^12–14^ In a previous analysis of the International Cardiac Arrest Research (I-CARE) database,^15,16^ representations from the Universal Brain Model (UBM),^17^ averaged over the last 5 minutes of each recording hour, predicted poor outcome with high discrimination but did not significantly outperform conventional quantitative EEG (qEEG) at 72 hours.^18^ That analysis treated each recording as a static average and sampled less than a tenth of the signal; it could not ask whether the course of the EEG over the first days adds information, how early prognosis becomes reliable, or what happens to patients whose early EEG points to a poor outcome.

We therefore embedded the full continuous recordings of all I-CARE patients, converted each recording hour into a risk score, and tested in a plan frozen before any feature was computed whether the trajectory of this score adds prognostic information to a static summary of the same recordings. Because a positive result could reflect either the course of the score or the way the score condenses each hour, we then separated the level of the score from its dynamics. Secondary questions were the earliest time at which poor outcome can be identified with few false positives, the outcome of patients whose early score predicts poor outcome, and how much information is lost by sampling 5 minutes per hour.

## Methods

### Design, data and plan

This retrospective prognostic study used the I-CARE EEG database (Brain Data Science Platform, version 2.0),^15,16^ which contains 1,020 adults who remained comatose after in-hospital or out-of-hospital cardiac arrest at seven academic hospitals and underwent continuous EEG. We kept the PhysioNet Challenge 2023 partitions: training (n=607), validation (n=107) and test (n=306); one hospital (code C) contributes only test patients.^19^ The statistical analysis plan was frozen on 15 December 2026, before any full-recording feature was computed or inspected; its cryptographic checksum was recorded at freezing (Supplementary Methods S1). The test labels had been used twice before, for the previous analysis of 5-minute clips;^18^ no feature of the present analysis existed at that time, all design choices were made on development data, and the pre-specified evaluation scored the test set once. Reporting follows TRIPOD+AI.^20^ De-identified data were obtained under a credentialed data use agreement; collection was approved by the contributing hospitals’ institutional review boards, and separate local approval was not required.

### Outcome and clinical variables

Outcome was the best Cerebral Performance Category within 6 months, dichotomised as good (categories 1–2) or poor (categories 3–5; positive class).^15,19^ Clinical variables were age, sex, time to return of spontaneous circulation, out-of-hospital arrest, shockable initial rhythm and targeted temperature (33 °C or 36 °C, coded as two indicators), imputed with the development median when missing. Examination findings, biomarkers, evoked potentials, sedation and the timing of withdrawal of treatment are not recorded in the database.

### EEG processing

The full recordings comprised 62,488 hourly files (2.56 terabytes), indexed by hour after return of spontaneous circulation. All files were downloaded, checked against the source listing and fully decoded; four header files of one patient had no signal file at the source and were excluded. Montage, scaling and artifact rules were unchanged from the previous analysis:^18^ signals were re-referenced to the 18-channel longitudinal bipolar montage and divided into non-overlapping 8-second windows, which were rejected if any sample was missing or if more than 30% of channels were flat (standard deviation <0.5 µV) or saturated (peak-to-peak amplitude >1,000 µV); files shorter than 40 seconds were skipped. Every accepted window was passed through the frozen UBM base encoder (checkpoint v0.1, 85 million parameters) with its pretraining preprocessing, and token embeddings were averaged to one 768-dimensional vector per window.^17^ For each 5-minute block we stored the mean embedding, 18 qEEG features computed with the previous code^18^ and the number of accepted windows; hourly values were window-weighted means of the blocks. The block covering the last 5 minutes of each file was flagged so that the previous clip-based approach could be reproduced; in two patients checked before extraction, reproduced clips had the same accepted windows and identical qEEG features, and embedding cosine similarities with the previous analysis had medians of 0.998 and 0.9997.

### Hourly risk score and trajectory features

An L2-penalised logistic regression mapped each hourly embedding to poor outcome, with one row per scored hour and hour not an input; the penalty was chosen by fivefold cross-validation maximising the AUROC (area under the receiver operating characteristic curve). Development patients received out-of-fold scores from folds grouped by patient (the penalty was chosen once on all development data), and test patients received scores from the model fitted on all development patients. The score s(h) is the logit of this model; it is an hourly EEG-derived risk score, referred to as the brain-state score in the plan. An identical score was built from the 18 qEEG features.

For a horizon H, 11 trajectory features were computed from all scored hours up to H: level features (most recent, mean, maximum and minimum score, and the fraction of hours with s(h)>0), dynamic features (standard deviation, least-squares slope over all hours and over the last 24 hours, and hour of the minimum) and two recording features (number of scored hours and first scored hour). The static summary was the mean hourly embedding up to H, the approach selected in the previous analysis.^18^

### Pre-specified models

Six models, each a standardised L2-penalised logistic regression with the penalty chosen by fivefold cross-validation of the AUROC, were specified: clinical variables alone; static summary plus clinical variables (snapshot model); trajectory plus clinical variables (trajectory model); static summary, trajectory and clinical variables (combined model); the qEEG trajectory plus clinical variables; and the static summary of last-5-minute blocks plus clinical variables (clip model). No model selection was performed. Validation data were used only to check the pipeline; for the test evaluation all models, including the hourly score, were refitted on the 714 development patients and applied to the test set at H=6, 12, …, 72 hours. Patients without any scored hour by H were excluded at that horizon only.

### Endpoints and statistical analysis

The primary endpoint was the difference in test-set AUROC at 72 hours between the combined and snapshot models, evaluated by paired patient-level bootstrap of the test predictions (2,000 resamples, models not refitted) and confirmed by DeLong’s test.^21^ Three key secondary contrasts were Holm-adjusted together: the same contrast at 24 and 48 hours, and the trajectory model versus the qEEG trajectory model at 72 hours. The earliest reliable time was the first horizon at which, at the development threshold (the threshold with the highest out-of-fold sensitivity at a false-positive rate ≤5%), the observed test false-positive rate was ≤5% and its upper two-sided exact 95% confidence limit ≤10%.

Late improvers were patients with s(h)>0 (predicted probability >0.5) at every scored hour up to 24 hours. Using hours between 24 and 72 hours, they were classified as improving (negative slope and s(h)<0 at the last such hour), worsening (positive slope and a last score above their mean score up to 24 hours), persistent (all others), or unclassifiable (fewer than 2 scored hours); development patients contributed out-of-fold scores. For the sampling question, last-5-minute and full-hour scores were compared by Pearson correlation and Bland–Altman analysis. Calibration (intercept, slope, Brier score),^22^ decision curves^23^ and the Challenge score (sensitivity at a false-positive rate ≤5% within each hospital)^19^ are reported at 72 hours.

Pre-specified sensitivity analyses were leave-one-hospital-out validation within development data, a complete-case analysis (at least 12 scored hours by 72 hours; computed after the test evaluation from the frozen test predictions because it had been omitted from the evaluation script), 100 permutations of training labels scored on validation data, and a check of the leakage that out-of-fold scoring prevents.

### Post hoc analyses

Prompted by pre-submission review, we added exploratory analyses (Supplementary Methods S1). From the frozen test predictions: test AUROC by hospital, a fixed cohort of patients scored by 18 hours, a landmark cohort with a scored hour within 6 hours before H, exclusion of Cerebral Performance Category 3, a hospital-cluster bootstrap of the primary contrast, the Brier score difference, and paired comparison with the predictions of the previous static model.^18^ Refitted on development data and applied to the test set: the mean hourly score, the most recent score, level features, and level plus dynamic features without the two recording features, each with clinical variables; the mean embedding of the last 24 recorded hours; a trajectory of the raw suppression fraction (proportion of epochs <10 µV) as an electrophysiological baseline;^8^ and the primary pair without time to return of spontaneous circulation. Analyses used Python 3.12, scikit-learn 1.10 and the universal-brain package 0.1.1 with seed 0.

## Results

### Patients and recordings

All 1,020 patients were analysed (Table 1). Poor outcome occurred in 651 (63.8%) overall and in 202 of 306 test patients (66.0%). The analysis used 56,992 scored recording hours; the median number up to 72 hours was 44 (interquartile range 25–53) in test patients, and the most recent scored hour was similar in patients with good and poor outcomes (median 69 and 67 hours). The number of test patients with a scored hour rose from 52 at 6 hours to 231 at 24 hours and 306 at 72 hours.

**Table 1.** Patient characteristics.

| **Characteristic** | **Training (n=607)** | **Validation (n=107)** | **Test (n=306)** |
|---|---|---|---|
| Age, years | 63 (52–72) | 61 (53–71) | 60 (50–72) |
| Male sex | 417 (69.0) | 76 (71.7) | 201 (65.7) |
| Time to return of spontaneous circulation, min | 19 (10–30) [missing 304] | 18 (11–30) [missing 48] | 17 (10–30) [missing 79] |
| Out-of-hospital arrest | 442 (78.1) | 75 (76.5) | 233 (82.9) |
| Shockable initial rhythm | 297 (51.7) | 50 (51.0) | 122 (40.7) |
| Targeted temperature 33 °C | 448 (88.0) | 86 (89.6) | 253 (96.6) |
| Hospitals (codes as released) | A 261, B 120, D 83, E 74, F 69 | A 45, B 20, D 18, E 16, F ≤10 | A 67, B 29, C 151, D 25, E 22, F 12 |
| Poor outcome (Cerebral Performance Category 3–5) | 382 (62.9) | 67 (62.6) | 202 (66.0) |
| Scored hours ≤72 h, median (IQR) | 45 (26.5–54) | 47 (27–59.5) | 44 (25–53) |
| Patients with ≥1 scored hour by 12 / 24 / 48 / 72 h | 315 / 527 / 593 / 606 | 49 / 91 / 101 / 107 | 115 / 231 / 290 / 306 |
| Scored recording hours, all | 32,734 | 6,759 | 17,499 |

Values are median (interquartile range, IQR) or n (%), percentages of patients with non-missing data. Counts between 1 and 10 are shown as ≤10. A scored hour is a recording hour with at least one accepted 8-second window.

### Primary and key secondary endpoints

At 72 hours, the combined model reached a test AUROC of 0.895 (95% confidence interval [CI] 0.858–0.927), compared with 0.866 (0.825–0.903) for the snapshot model (Table 2, Fig 1A). The difference of 0.029 (0.012–0.046; bootstrap P≤0.001; DeLong P<0.001) confirmed the primary hypothesis; with hospitals resampled as clusters the interval was 0.009–0.042. The combined model did not improve on the snapshot model at 24 hours (0.000, −0.011 to 0.013; Holm-adjusted P=0.95) but did at 48 hours (0.022, 0.006–0.039; Holm-adjusted P=0.039). The UBM trajectory model outperformed the qEEG trajectory model at 72 hours (0.918 vs 0.876; difference 0.043, 0.007–0.080; Holm-adjusted P=0.039).

**Table 2.** Test-set AUROC (95% CI) by horizon.

| **Model** | **Inputs** | **24 h (n=231; poor 149)** | **48 h (n=290; poor 190)** | **72 h (n=306; poor 202)** |
|---|---|---|---|---|
| Clinical | Clinical variables | 0.782 (0.721–0.842) | 0.770 (0.713–0.825) | 0.774 (0.718–0.825) |
| Snapshot | Static summary + clinical | 0.897 (0.856–0.932) | 0.874 (0.833–0.909) | 0.866 (0.825–0.903) |
| Trajectory | UBM trajectory + clinical | 0.910 (0.872–0.944) | 0.916 (0.883–0.945) | 0.918 (0.885–0.947) |
| Combined | Static summary + UBM trajectory + clinical | 0.897 (0.857–0.933) | 0.895 (0.860–0.927) | 0.895 (0.858–0.927) |
| qEEG trajectory | qEEG trajectory + clinical | 0.856 (0.801–0.905) | 0.869 (0.825–0.907) | 0.876 (0.835–0.914) |
| Clip | Static summary of last-5-min blocks + clinical | 0.893 (0.850–0.930) | 0.858 (0.814–0.896) | 0.863 (0.821–0.902) |

**FIGURE 1:**
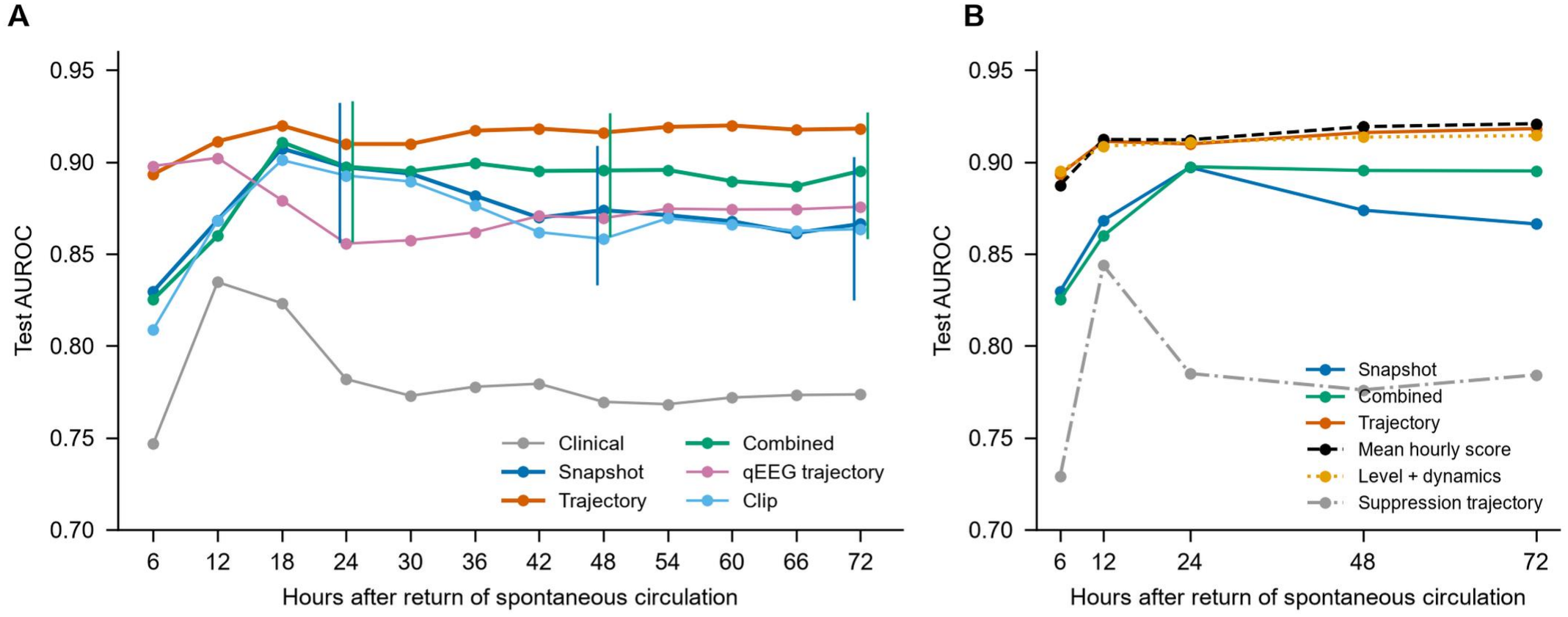
Discrimination over time on the test set. (A) Area under the receiver operating characteristic curve (AUROC) of the six pre-specified models at each horizon from 6 to 72 hours after return of spontaneous circulation; vertical bars show 95% bootstrap confidence intervals for the snapshot and combined models at the pre-specified horizons (24, 48 and 72 hours). Numbers of test patients with at least one scored hour were 52, 115, 171, 231, 252, 260, 276, 290, 298, 302, 306 and 306. (B) Post hoc decomposition (exploratory): pre-specified snapshot, combined and trajectory models compared with the mean hourly score plus clinical variables, level and dynamic trajectory features without the two recording features plus clinical variables, and a trajectory of the raw suppression fraction (proportion of epochs <10 µV) plus clinical variables, refitted at 6, 12, 24, 48 and 72 hours. Snapshot, static summary plus clinical variables; trajectory, UBM trajectory plus clinical variables; combined, static summary plus trajectory plus clinical variables; clip, static summary of the last 5 minutes of each hour plus clinical variables.

### Level versus course of the score

In post hoc analyses (Table 3, Fig 1B), the mean hourly score with clinical variables reached 0.921 (0.889–0.949) at 72 hours, equal to the trajectory model (difference −0.003, −0.013 to 0.007), and already exceeded the snapshot model at 6 hours (0.887 vs 0.830). Adding the dynamic features to the level features did not improve discrimination (0.914 vs 0.911; difference −0.001 to 0.008), and removing the recording features left it unchanged. In the trajectory model the largest standardised weights were on the fraction of poor-leaning hours, the most recent, mean and minimum scores (0.35–0.40), and slopes had weights of 0.10 or less (Supplementary Table S6). The snapshot model was weaker than the previous static model in the same patients (0.866 vs 0.893; difference −0.027, −0.044 to −0.010), which the combined model matched (0.895, P=0.75); the trajectory model exceeded it at 72 hours (difference 0.026, 0.004–0.048) but not at 24 or 48 hours. A trajectory of the suppression fraction reached 0.784. The suppression fraction correlated weakly with the score (Spearman 0.17), but 98% of hours with more than 90% suppression were poor-leaning.

**Table 3.**
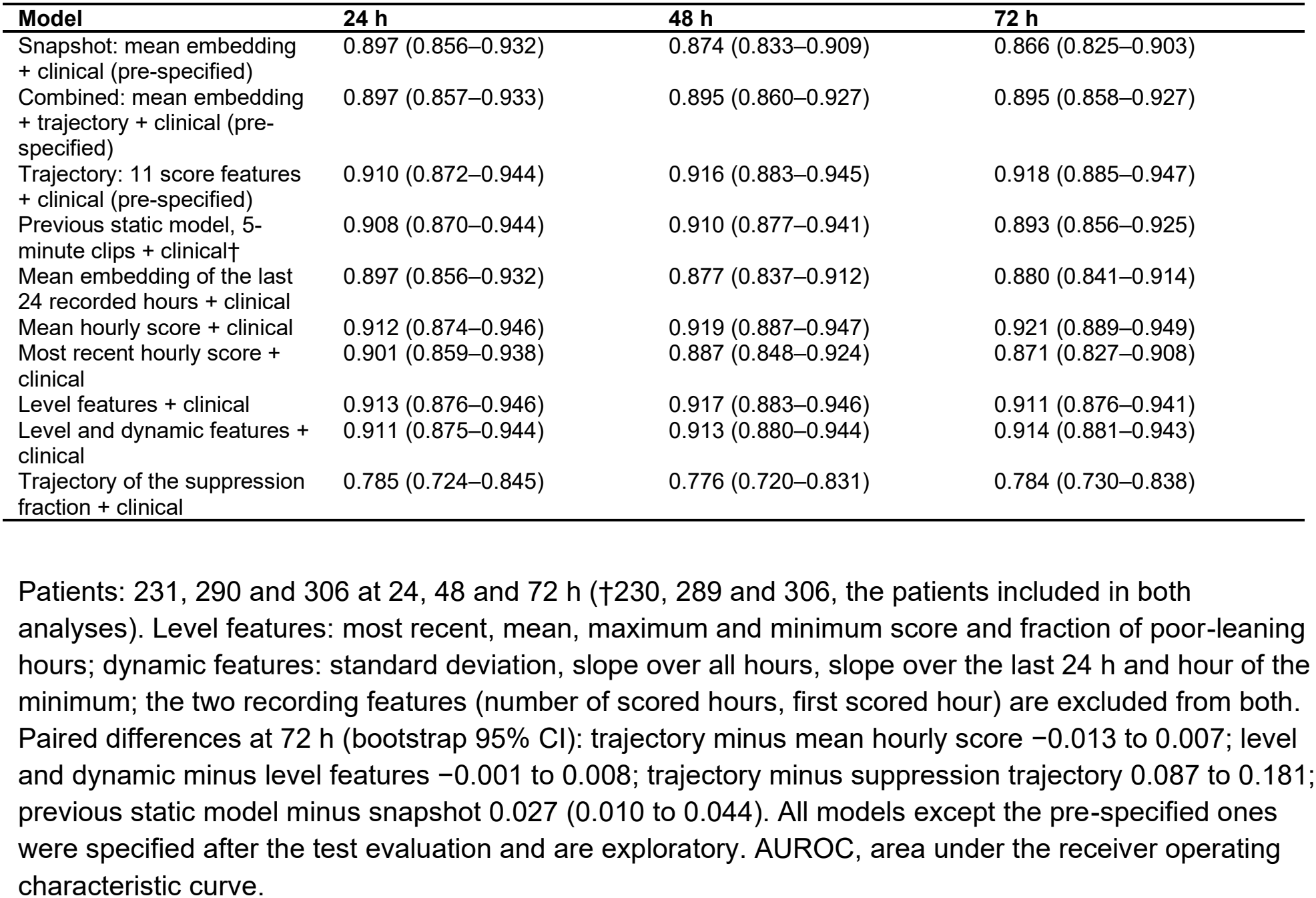
Post hoc decomposition of the trajectory model: level versus course of the hourly score (test set, AUROC with 95% CI)

| **Model** | **24 h** | **48 h** | **72 h** |
|---|---|---|---|
| Snapshot: mean embedding + clinical (pre-specified) | 0.897 (0.856–0.932) | 0.874 (0.833–0.909) | 0.866 (0.825–0.903) |
| Combined: mean embedding + trajectory + clinical (pre-specified) | 0.897 (0.857–0.933) | 0.895 (0.860–0.927) | 0.895 (0.858–0.927) |
| Trajectory: 11 score features + clinical (pre-specified) | 0.910 (0.872–0.944) | 0.916 (0.883–0.945) | 0.918 (0.885–0.947) |
| Previous static model, 5-minute clips + clinical† | 0.908 (0.870–0.944) | 0.910 (0.877–0.941) | 0.893 (0.856–0.925) |
| Mean embedding of the last 24 recorded hours + clinical | 0.897 (0.856–0.932) | 0.877 (0.837–0.912) | 0.880 (0.841–0.914) |
| Mean hourly score + clinical | 0.912 (0.874–0.946) | 0.919 (0.887–0.947) | 0.921 (0.889–0.949) |
| Most recent hourly score + clinical | 0.901 (0.859–0.938) | 0.887 (0.848–0.924) | 0.871 (0.827–0.908) |
| Level features + clinical | 0.913 (0.876–0.946) | 0.917 (0.883–0.946) | 0.911 (0.876–0.941) |
| Level and dynamic features + clinical | 0.911 (0.875–0.944) | 0.913 (0.880–0.944) | 0.914 (0.881–0.943) |
| Trajectory of the suppression fraction + clinical | 0.785 (0.724–0.845) | 0.776 (0.720–0.831) | 0.784 (0.730–0.838) |

Patients: 231, 290 and 306 at 24, 48 and 72 h (†230, 289 and 306, the patients included in both analyses). Level features: most recent, mean, maximum and minimum score and fraction of poor-leaning hours; dynamic features: standard deviation, slope over all hours, slope over the last 24 h and hour of the minimum; the two recording features (number of scored hours, first scored hour) are excluded from both. Paired differences at 72 h (bootstrap 95% CI): trajectory minus mean hourly score −0.013 to 0.007; level and dynamic minus level features −0.001 to 0.008; trajectory minus suppression trajectory 0.087 to 0.181; previous static model minus snapshot 0.027 (0.010 to 0.044). All models except the pre-specified ones were specified after the test evaluation and are exploratory. AUROC, area under the receiver operating characteristic curve.

In a fixed cohort of 171 test patients scored by 18 hours, snapshot AUROCs were 0.902–0.913 from 18 to 72 hours and trajectory AUROCs 0.920–0.939, so the decline of the snapshot curve in the full test set (from 0.907 at 18 hours to 0.866) reflected changing case mix.

### Earliest reliable time

At the development threshold, the false-positive criterion was first met at 18 hours by the combined and snapshot models, with sensitivities of 52.8% and 63.0% and a false-positive rate of 1.6% (upper confidence limit 8.5%; Fig 2, Supplementary Table S7), and at 12 hours by the clip model (sensitivity 36.1%). The combined and clip models met the criterion at every later horizon and the snapshot model failed it at 72 hours (5.8%, upper limit 12.1%). Because the upper limit can fall below 10% only with at least 36 patients with a good outcome, horizons before 12 hours could not meet the criterion.

**FIGURE 2:**
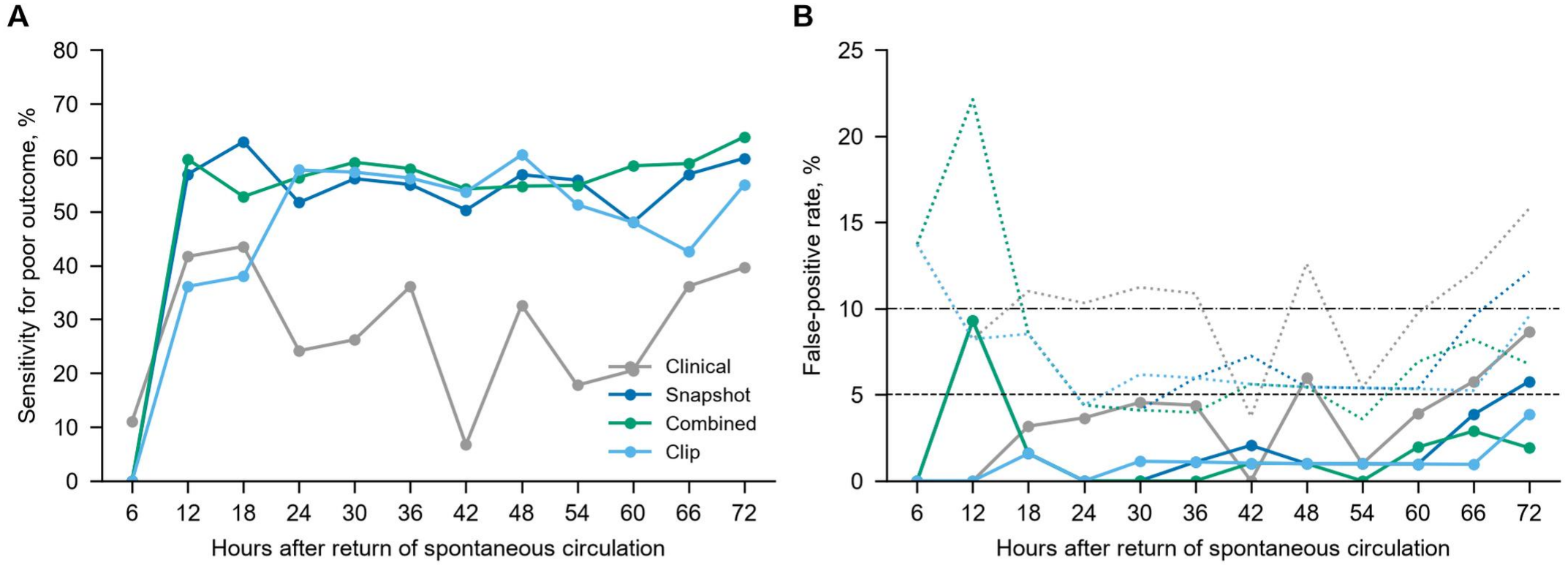
Earliest reliable identification of poor outcome. (A) Sensitivity for poor outcome and (B) false-positive rate (solid lines) with upper exact 95% confidence limit (dotted lines) on the test set, at thresholds fixed on development out-of-fold predictions (the most sensitive threshold with an out-of-fold false-positive rate ≤5%). Dashed and dash-dotted lines mark the pre-specified criterion (observed rate ≤5% and upper limit ≤10%); because the upper limit falls below 10% only with at least 36 patients with a good outcome, no model could meet it at 6 hours (25 patients with a good outcome). The combined and snapshot models first met the criterion at 18 hours and the clip model at 12 hours; the combined and clip models met it at every later horizon, and the snapshot model failed it at 72 hours.

### Late improvers

Of 1,020 patients, 367 had a poor-leaning score at every scored hour up to 24 hours (median 11 scored hours); 37 of them (10.1%, 95% CI 7.2–13.6%) had a good outcome (Table 4, Fig 3). The score improved after 24 hours in 35 patients, of whom 15 (43%, 26–61%) had a good outcome, and persisted in 216, of whom 15 (7%, 4–11%) had a good outcome; good outcomes were ≤10 in the worsening (n=83) and unclassifiable (n=33) groups. With a stricter threshold (predicted probability >0.8), 152 patients were poor-leaning throughout the first day and ≤10 had a good outcome.

**Table 4.** Outcome of patients with a poor-leaning hourly score throughout the first 24 hours (all partitions, n=367 of 1,020)

| **Course of the score, 24–72 h** | **Patients** | **Good outcome, n (%; 95% CI)** |
|---|---|---|
| Improving (negative slope and good-leaning at the last hour ≤72 h) | 35 | 15 (43; 26–61) |
| Persistent | 216 | 15 (7; 4–11) |
| Worsening (positive slope and last score above the first-day mean) | 83 | ≤10 |
| Unclassifiable (fewer than 2 scored hours between 24 and 72 h) | 33 | ≤10 |
| Total | 367 | 37 (10; 7–14) |

Poor-leaning: hourly score >0 (predicted probability of poor outcome >0.5) at every scored hour up to 24 h. Development patients have out-of-fold scores. Exact (Clopper–Pearson) confidence intervals. Counts between 1 and 10 are shown as ≤10.

**FIGURE 3:**
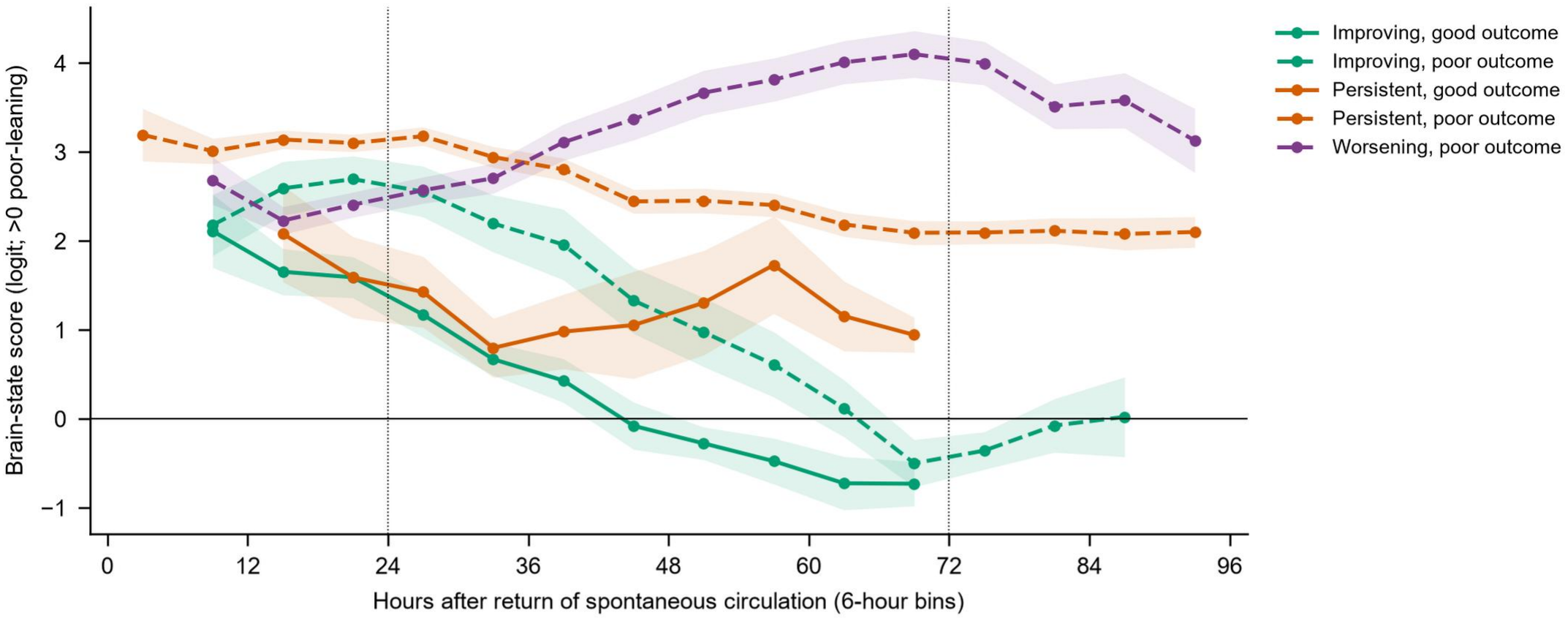
Course of the hourly score in patients with a poor-leaning score throughout the first 24 hours (n=367; all partitions, development patients with out-of-fold scores), by course between 24 and 72 hours and by outcome. Points are means of hourly scores in 6-hour bins, shaded areas approximate 95% confidence intervals of patient-hour means; bins with fewer than 30 patient-hours and the worsening group with good outcome (≤10 patients) are not shown. Scores above zero indicate a predicted probability of poor outcome above 0.5. Dotted vertical lines mark 24 and 72 hours.

### Sampling density, calibration and robustness

Over 40,281 patient-hours, last-5-minute and full-hour scores correlated (r=0.94; mean difference −0.01, limits of agreement −1.66 to 1.64; Fig 4), and the clip and snapshot models did not differ at 72 hours (0.863 vs 0.866). The combined model had a lower Brier score than the snapshot model (0.127 vs 0.142; difference −0.016, −0.024 to −0.007); calibration slopes ranged from 0.91 (clip) to 1.33 (trajectory), indicating underconfident risks for the combined, trajectory, clinical and qEEG trajectory models (Supplementary Table S7). In hospital C, which contributed no development data (n=151), AUROCs were 0.884, 0.909 and 0.931 for the snapshot, combined and trajectory models. The primary difference persisted in the landmark cohort at 72 hours (n=171; 0.906 vs 0.882), after exclusion of Cerebral Performance Category 3 (0.897 vs 0.868), without time to return of spontaneous circulation (0.893 vs 0.866) and in the complete-case analysis (n=283; 0.903 vs 0.877, difference 0.025). In leave-one-hospital-out validation, the trajectory model reached 0.881–0.948 in four held-out hospitals and 0.647 in hospital B, where clinical variables were best (0.728; Supplementary Table S2). With permuted training labels, the mean validation AUROC was 0.499 (2.5th–97.5th percentile 0.371–0.619). Scoring the hours in-sample instead of out-of-fold inflated the cross-validated training AUROC of the trajectory model from 0.879 to 0.936.

**FIGURE 4:**
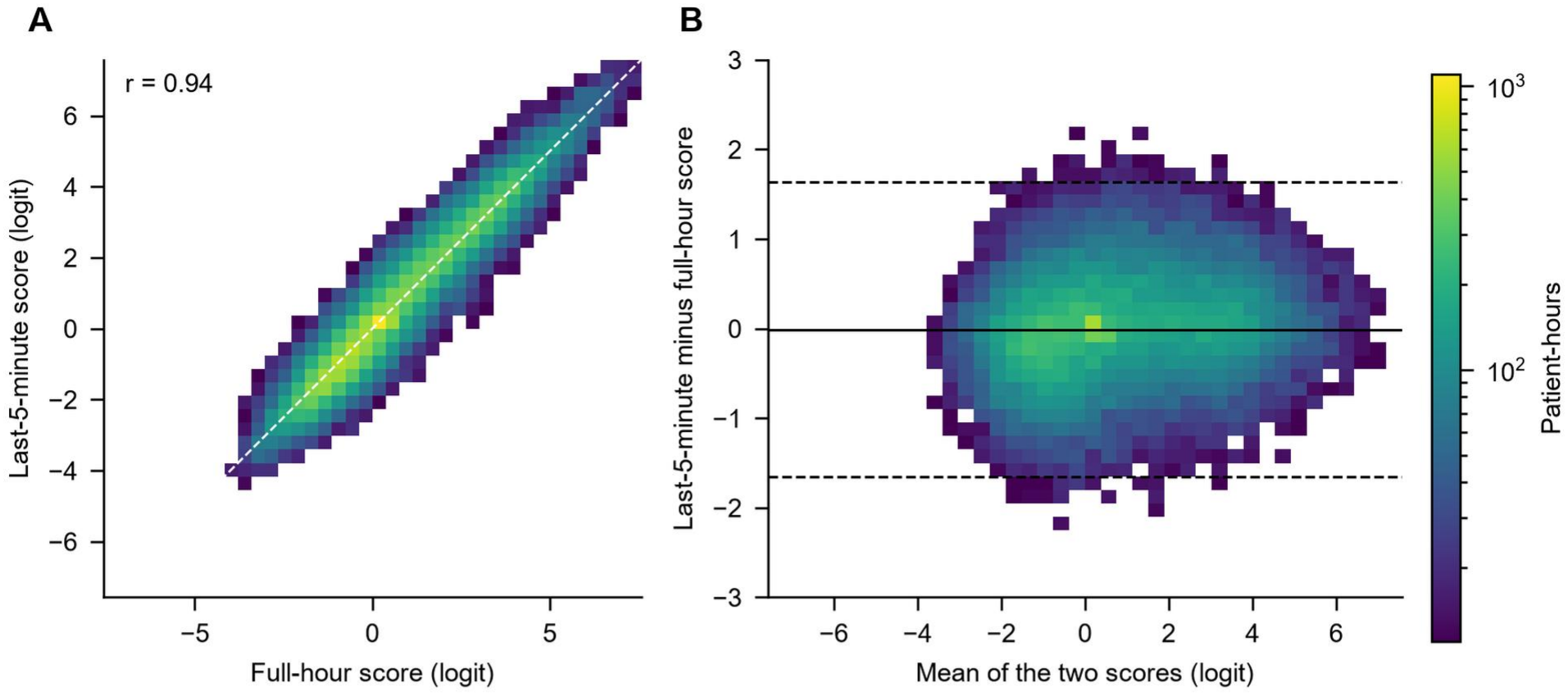
Agreement between scores from the last 5 minutes and from the full recording hour (40,281 patient-hours up to 72 hours). (A) Two-dimensional histogram of last-5-minute versus full-hour scores with the line of identity. (B) Bland–Altman plot; the solid line shows the mean difference and dashed lines the 95% limits of agreement. Cells with fewer than 11 patient-hours are not shown.

## Discussion

In 1,020 patients with continuous EEG after cardiac arrest, adding a trajectory of hourly foundation-model scores to a static summary improved discrimination at 48 and 72 hours, as pre-specified. Post hoc decomposition showed that the improvement did not come from the course of the score. The mean of the hourly scores alone was as discriminative as all trajectory features, slopes and variability added nothing to the level of the score, and the advantage was present at 6 hours, before any course could be observed. The information lay in scoring each hour and averaging the scores.

Why should an average of hourly scores outperform an average of hourly embeddings, when both summarise the same hours? The hourly score is a supervised projection learned from about 40,000 patient-hours, whereas the snapshot model must estimate 768 coefficients from 714 patients, and the previous static implementation from the same clips performed better (0.893) than the present snapshot model. The trajectory hypothesis was therefore tested against a comparator that was weaker than necessary, and its confirmation reflects how the hours were condensed rather than how they evolved. The averaged score exceeded the previous static model only at 72 hours, by 0.026, in a post hoc comparison. We report the pre-specified result as planned and its decomposition alongside it, because the decomposition changes the interpretation.

The absence of added value from dynamics contrasts with studies in which time-resolved EEG improved on single measurements.^7,8,24,25^ The comparisons differ: earlier work compared trends with measurements at one time, whereas here the reference already summarised every recorded hour, and the hour-level score captured much of what distinguishes patients, including suppression, which was almost always scored as poor-leaning. Once the average level of a rich hourly score is known, when and how it changes appears to add little. The representation mattered: built identically, the UBM score outperformed the qEEG score and a trajectory of the suppression fraction, and earlier work has shown related advantages for learned EEG representations in I-CARE.^26^

Reliable identification of poor outcome required 18 hours with the full-recording models and 12 hours with the clip model, with upper confidence limits of the false-positive rate up to 8.5%, higher than is expected of indicators used to limit treatment.^3^ The criterion depends on the number of patients with a good outcome at each horizon, and differences of a few false positives did not distinguish the models. The 5% threshold is a Challenge convention, not a guideline standard. These models are research tools and should not be used to withdraw life-sustaining treatment.

One in ten patients whose score pointed to a poor outcome throughout the first day had a good outcome, including 15 of 216 whose hourly score remained poor-leaning through 72 hours. The improving group is partly defined by the outcome-trained score itself and by continued recording, and improvement may reflect rewarming or reduced sedation, which are not recorded. Withdrawal of treatment removed patients before they could improve, so these proportions are biased by self-fulfilling prophecy.^27^ The analysis is descriptive, but it argues against fixing a prognosis on first-day EEG.^2,3^

Sampling the last 5 minutes of each hour reproduced the full-hour score closely and gave the same static discrimination, so continuous embedding of whole recordings was not needed for a static summary; whether an average of 5-minute scores performs as well as an average of full-hour scores was not tested.

This study has limitations. First, the test labels had been used twice for the previous analysis, and the decomposition and several robustness analyses were post hoc evaluations of the test set; external validation is needed. Second, performance varied between hospitals, and in hospital B clinical variables discriminated best. Third, I-CARE contains no information on sedation or the timing of withdrawal of treatment; the most recent recorded hour did not differ by outcome, but informative truncation cannot be excluded. Fourth, test-set scores came from the full development fit and were slightly higher on average than development out-of-fold scores (mean logit 1.10 vs 0.92), and several models were underconfident, partly because penalties were tuned for discrimination. Fifth, outcome was assessed by telephone or chart review after decisions that were partly based on EEG.^27^ Sixth, the clinical model contained arrest characteristics only, with frequent missing time to return of spontaneous circulation, so gains over it do not represent gains over multimodal assessment.

In conclusion, hour-by-hour foundation-model scoring of continuous EEG after cardiac arrest predicted poor outcome with high discrimination, and the information resided in the average level of the hourly scores rather than in their course. A static average of embeddings understated this information, and no model allowed reliable prognosis before 18 hours.

## Acknowledgements

The author thanks the I-CARE consortium and the Brain Data Science Platform for making the data available. This work received no specific funding.

## Author Contributions

P.C.H. contributed to the conception and design of the study, the acquisition and analysis of data, and drafting the manuscript and figures.

## Data Availability

I-CARE is available to credentialed users from the Brain Data Science Platform (doi:10.60508/2xr5-3368); the data use agreement does not permit redistribution. The UBM weights are available from Hugging Face (facebook/universal-brain-base). The frozen statistical analysis plan, the analysis code and aggregate results are deposited at Zenodo (doi:10.5281/zenodo.25309301).

## Use of Artificial Intelligence

The author used Claude (Anthropic; Claude Opus 5.5, accessed through Claude Code, December 2026) to write and test analysis and plotting code, run the analyses on the author’s workstation, search for and verify references, draft and edit the manuscript, and simulate pre-submission peer review. The tool was not used to create or alter data, and no patient-level data were sent to it. The author reviewed all outputs and takes full responsibility for the content.

## References

1. Elmer J, Torres C, Aufderheide TP, et al. Association of early withdrawal of life-sustaining therapy for perceived neurological prognosis with mortality after cardiac arrest. Resuscitation 2016;102:127–135.

2. Rajajee V, Muehlschlegel S, Wartenberg KE, et al. Guidelines for neuroprognostication in comatose adult survivors of cardiac arrest. Neurocrit Care 2023;38:533–563.

3. Nolan JP, Sandroni C, Cariou A, et al. European Resuscitation Council and European Society of Intensive Care Medicine guidelines 2025: post-resuscitation care. Intensive Care Med 2025;51:2213–2288.

4. Ruijter BJ, Tjepkema-Cloostermans MC, Tromp SC, et al. Early electroencephalography for outcome prediction of postanoxic coma: a prospective cohort study. Ann Neurol 2019;86:203–214.

5. Hofmeijer J, Beernink TM, Bosch FH, et al. Early EEG contributes to multimodal outcome prediction of postanoxic coma. Neurology 2015;85:137–143.

6. Cloostermans MC, van Meulen FB, Eertman CJ, et al. Continuous electroencephalography monitoring for early prediction of neurological outcome in postanoxic patients after cardiac arrest: a prospective cohort study. Crit Care Med 2012;40:2867–2875.

7. Ghassemi MM, Amorim E, Alhanai T, et al. Quantitative electroencephalogram trends predict recovery in hypoxic-ischemic encephalopathy. Crit Care Med 2019;47:1416–1423.

8. Elmer J, Gianakas JJ, Rittenberger JC, et al. Group-based trajectory modeling of suppression ratio after cardiac arrest. Neurocrit Care 2016;25:415–423.

9. Rey A, Rossetti AO, Miroz JP, et al. Late awakening in survivors of postanoxic coma: early neurophysiologic predictors and association with ICU and long-term neurologic recovery. Crit Care Med 2019;47:85–92.

10. Lee DH, Cho YS, Lee BK, et al. Late awakening is common in settings without withdrawal of life-sustaining therapy in out-of-hospital cardiac arrest survivors who undergo targeted temperature management. Crit Care Med 2022;50:235–244.

11. Paul M, Bougouin W, Geri G, et al. Delayed awakening after cardiac arrest: prevalence and risk factors in the Parisian registry. Intensive Care Med 2016;42:1128–1136.

12. Kuruppu G, Wagh N, Kremen V, et al. EEG foundation models: a critical review of current progress and future directions. J Neural Eng 2026;23:021001.

13. Sun C, Karakis I, Herlopian A, et al. Toward unified and comprehensive automated electroencephalogram interpretation: a multicentre development and validation of an electroencephalogram foundation model. Lancet Digit Health 2026;8:101039.

14. Jiang WB, Zhao LM, Lu BL. Large brain model for learning generic representations with tremendous EEG data in BCI. In: International Conference on Learning Representations; 2024. doi:10.48550/arXiv.2405.18765.

15. Amorim E, Zheng WL, Ghassemi MM, et al. The International Cardiac Arrest Research Consortium Electroencephalography Database. Crit Care Med 2023;51:1802–1811.

16. Amorim E, Zheng W, Ghassemi M, et al. I-CARE: International Cardiac Arrest REsearch consortium Electroencephalography Database (version 2.0). Brain Data Science Platform; 2026. doi:10.60508/2xr5-3368.

17. Banville H, d’Ascoli S, Dahan S, et al. Universal Brain Model: a unified architecture to scale with human brain activity. Meta FAIR; 2026. Available at: https://github.com/facebookresearch/universal-brain. Accessed December 11, 2026.

18. Huang PC. Frozen brain foundation model representations versus quantitative electroencephalography for predicting neurological outcome after cardiac arrest. medRxiv 2026. doi:10.64898/2026.12.11.26370282.

19. Reyna MA, Amorim E, Sameni R, et al. Predicting neurological recovery from coma after cardiac arrest: the George B. Moody PhysioNet Challenge 2023. Comput Cardiol 2023;50:1–4.

20. Collins GS, Moons KGM, Dhiman P, et al. TRIPOD+AI statement: updated guidance for reporting clinical prediction models that use regression or machine learning methods. BMJ 2024;385:e078378.

21. DeLong ER, DeLong DM, Clarke-Pearson DL. Comparing the areas under two or more correlated receiver operating characteristic curves: a nonparametric approach. Biometrics 1988;44:837–845.

22. Van Calster B, McLernon DJ, van Smeden M, et al. Calibration: the Achilles heel of predictive analytics. BMC Med 2019;17:230.

23. Vickers AJ, Elkin EB. Decision curve analysis: a novel method for evaluating prediction models. Med Decis Making 2006;26:565–574.

24. Zheng WL, Amorim E, Jing J, et al. Predicting neurological outcome from electroencephalogram dynamics in comatose patients after cardiac arrest with deep learning. IEEE Trans Biomed Eng 2022;69:1813–1825.

25. Amorim E, Zheng WL, Jing J, et al. Neurophysiology state dynamics underlying acute neurologic recovery after cardiac arrest. Neurology 2023;101:e940–e952.

26. Krumm L, Kranz DD, Halimeh M, et al. Toward a universal map of EEG: a semantic, low-dimensional manifold for EEG classification, clustering, and prognostication. Ann Neurol 2025;98:357–368.

27. Sandroni C, Cronberg T, Sekhon M. Brain injury after cardiac arrest: pathophysiology, treatment, and prognosis. Intensive Care Med 2021;47:1393–1414.

