## Supplementary Material for "Hourly Foundation-Model Scoring of Continuous Electroencephalography after Cardiac Arrest: Level, Not Trajectory, Carries Prognostic Information"


Peng Chan Huang


#### Supplementary Methods S1. Analysis plan, prior use of the test set, and deviations

**Analysis plan.** The statistical analysis plan (version 1.0) was frozen on 15 December 2026 at 16:37 (Taipei time), before any full-recording embedding or qEEG feature had been computed or inspected (SHA-256 of the plan file d371963fe6281f05499b974d6aae007f9eb6318b2fe36f38c8dbd9085333b314). Feature extraction ran from 15 December 18:10 to 17 December 00:25 and, for one patient whose source lacked four signal files, until shortly afterwards. The pipeline check on the validation set involved no choice between models. The test set was evaluated once, on 17 December 2026 at 00:47; the evaluation script refuses to run a second time once its result file exists.

**Prior use of the test set.** The I-CARE test labels had been used in the author's previous analysis of 5-minute clips (ref. 18 of the main text): a simpler configuration on 11 December 2026 and a pre-specified configuration on 12 December 2026. No feature of the present analysis existed at that time. The present questions (trajectory, earliest reliable time, late improvers, sampling density) and all model specifications were fixed in the plan without reference to test-set results of the present features; the previous test results were known, which cannot be undone and is listed as a limitation.

**Deviations from the plan.**

1. The complete-case analysis (plan §7.2) was omitted from the evaluation script by mistake. It was computed after the test evaluation from the frozen test predictions written by that evaluation, without refitting any model, and is reported in Supplementary Table S4.

2. For figures, the brain-state score was recomputed with the identical deterministic pipeline (same data, penalty and seed); reproduction was verified against the stored late-improver results (367 of 367 patients identical in class and slope).

3. In the plan the static model with last-5-minute blocks is called CLIP-SNAP+CLIN; it is the "clip model" of the main text. Model names in the plan map to the main text as follows: CLIN, clinical; SNAP+CLIN, snapshot; TRAJ+CLIN, trajectory; SNAP+TRAJ+CLIN, combined; QTRAJ+CLIN, qEEG trajectory.

4. The comparison of the trajectory and combined models was not pre-specified and is exploratory. The comparison with the predictions of the previous analysis (Supplementary Table S5) and the standardised coefficients of the trajectory model (Supplementary Table S6) are descriptive post hoc analyses.

5. Post hoc analyses. After the test evaluation and in response to pre-submission review, exploratory analyses were added (main text, Post hoc analyses; Table 3; Fig 1B; Supplementary Tables S2, S7 and S8). Analyses using the frozen test predictions did not refit any model. Refitted analyses used the same development data, penalty search, seed and hourly scorer as the pre-specified models, and each was evaluated once on the test set. The refitted pre-specified models reproduced the frozen test AUROCs at every horizon (e.g. 0.866, 0.895 and 0.918 at 72 h). None of these analyses was used to select a model.

6. Late-improver window: classification used scored hours between 24 and 72 h, as in the plan (§6.3, $s(72) < 0$ for improvement); "unclassifiable" denotes fewer than 2 scored hours in this window. Worsening

was defined as a positive slope with a last score above the patient's mean score up to 24 h; all other patients were classed as persistent.

7. Small counts: in accordance with the data provider's practice, counts of patients between 1 and 10 are shown as ≤10, and figure cells with fewer than 11 patient-hours are not shown.

**Hourly score (brain-state score in the plan).** For the validation check, the score was fitted on the 607 training patients (penalty 0.00316 by fivefold cross-validation) with out-of-fold scores for training patients. For the test evaluation it was refitted on the 714 development patients (penalty 0.01), with out-of-fold scores (five folds, stratified and grouped by patient) for development patients and scores from the full development fit for test patients. The penalty grid was the one used in the previous analysis. The qEEG score used the same procedure (penalty 3.16 at test).

**Penalty selection.** Penalties of the hourly scorer and of all second-stage models were chosen by fivefold cross-validation maximising the AUROC (scikit-learn LogisticRegressionCV, scoring "roc_auc"), which does not target calibration. The hourly scorer penalty was chosen once on all development data and reused within the out-of-fold folds. Hourly scorer rows are weighted by recording length, so patients with longer recordings contribute more rows. Patients without a last-5-minute block by H received the development median of the clip summary. The development threshold is the lowest probability threshold (most sensitive) at which the out-of-fold false-positive rate was ≤5%.

**Trajectory features.** At horizon H, from all hours ≤H with at least one accepted window: last, mean, maximum, minimum and standard deviation of $s(h)$; least-squares slope over all hours and over hours within the last 24 hours before H; hour of the minimum; fraction of hours with $s(h)>0$; number of scored hours; and first scored hour. Slopes were set to zero with fewer than two hours and the standard deviation with fewer than three.

**Quantitative EEG features.** Identical to the previous analysis: log relative delta, theta, alpha and beta power and log total power; fractions of 0.5-s epochs below 5 and 10 µV peak to peak; 90% spectral edge frequency; spectral entropy; log (theta+alpha)/delta ratio; log amplitude standard deviation; line length; Hjorth mobility and complexity; brain symmetry index; mean absolute interchannel correlation; kurtosis; and the between-window variability of total power.

**Data handling.** The 62,488 hourly files (2.56 TB) were downloaded from the Brain Data Science Platform between 12 and 15 December 2026, checked against the source listing (no file missing) and fully decoded (sample counts and per-channel checksums). Four header files of patient 0647 (hours 110–113) have no signal file at the source; these hours were excluded and the patient's remaining 135 hours were used.

**Software.** Python 3.12.10, scikit-learn 1.10.0, NumPy 2.5.5, SciPy 1.18.1, PyTorch 2.14.1 and universal-brain 0.1.1 (weights facebook/universal-brain-base, checkpoint v0.1, Hugging Face revision dacd78fe5461a94a094c3fbba84858eff74de3a7). The Challenge score was re-implemented from its published definition. Random seeds were fixed at 0.

### Supplementary Table S1. TRIPOD+AI checklist

| Section | Item | Location |
| --- | --- | --- |
| Title | 1 | Title |
| Abstract | 2 | Abstract |
| Background | 3a–c | Introduction; health inequalities not addressed (hospital-level heterogeneity in Supplementary Table S2) |
| Objectives | 4 | Introduction, final paragraph |
| Data | 5a–b | Methods, Design, data and plan; ref. 15 |
| Participants | 6a–c | Methods, Design; Outcome and clinical variables; Table 1 |
| Data preparation | 7 | Methods, EEG processing; Supplementary Methods S1 |
| Outcome | 8a–c | Methods, Outcome and clinical variables |
| Predictors | 9a–c | Methods, EEG processing; Hourly risk score and trajectory features |
| Sample size | 10 | Fixed by the database; 202 events and 104 non-events in the test set |
| Missing data | 11 | Methods, Outcome and clinical variables; Models (exclusion at each horizon) |
| Analytical methods | 12a–g | Methods, Models; Endpoints and statistical analysis; Supplementary Methods S1 |
| Class imbalance | 13 | None applied; calibration reported |
| Fairness | 14 | Leave-one-hospital-out analysis |
| Model output | 15 | Probability; fixed development threshold (Methods) |
| Development vs evaluation | 16 | Table 1 |
| Ethics | 17 | Methods, Design, data and plan |
| Open science | 18a–f | Acknowledgements; Potential Conflicts of Interest; Supplementary Methods S1; Data Availability |
| Patient involvement | 19 | None |
| Participants | 20a–c | Results, Patients and recordings; Table 1 |
| Development | 21 | Table 1; Table 2 |
| Specification | 22 | Methods; Supplementary Table S6; code (Zenodo) |
| Performance | 23a–b | Tables 2–3; Figs 1–2; Supplementary Tables S2–S4 |
| Updating | 24 | Not applicable |
| Interpretation | 25–26 | Discussion |
| Usability | 27a–c | Methods, EEG processing; Discussion (research use only) |

### Supplementary Table S2. Leave-one-hospital-out validation within the development data (72 h, AUROC)

| Held-out hospital | Patients | Clinical | Snapshot | Combined | Trajectory (post hoc) |
| --- | --- | --- | --- | --- | --- |
| A | 306 | 0.666 | 0.819 | 0.844 | 0.898 |
| B | 140 | 0.728 | 0.657 | 0.651 | 0.647 |
| D | 101 | 0.737 | 0.760 | 0.775 | 0.881 |
| E | 90 | 0.762 | 0.947 | 0.965 | 0.948 |
| F | 76 | 0.680 | 0.882 | 0.907 | 0.911 |

All models, including the hourly scorer, were refitted on the remaining development hospitals. Hospital C contributes only test patients.

### Supplementary Table S3. Test-set AUROC at every horizon

| Hours | Patients (poor) | Clinical | Snapshot | Trajectory | Combined | qEEG trajectory | Clip |
| --- | --- | --- | --- | --- | --- | --- | --- |
| 6 | 52 (27) | 0.747 | 0.830 | 0.893 | 0.825 | 0.898 | 0.809 |
| 12 | 115 (72) | 0.835 | 0.868 | 0.911 | 0.860 | 0.902 | 0.868 |
| 18 | 171 (108) | 0.823 | 0.907 | 0.920 | 0.911 | 0.879 | 0.901 |
| 24 | 231 (149) | 0.782 | 0.897 | 0.910 | 0.897 | 0.856 | 0.893 |
| 30 | 252 (164) | 0.773 | 0.894 | 0.910 | 0.895 | 0.857 | 0.889 |
| 36 | 260 (169) | 0.778 | 0.882 | 0.917 | 0.899 | 0.862 | 0.876 |
| 42 | 276 (179) | 0.779 | 0.870 | 0.918 | 0.895 | 0.871 | 0.862 |
| 48 | 290 (190) | 0.770 | 0.874 | 0.916 | 0.895 | 0.869 | 0.858 |
| 54 | 298 (197) | 0.768 | 0.871 | 0.919 | 0.896 | 0.875 | 0.869 |
| 60 | 302 (200) | 0.772 | 0.868 | 0.920 | 0.890 | 0.874 | 0.866 |
| 66 | 306 (202) | 0.773 | 0.861 | 0.918 | 0.887 | 0.874 | 0.862 |
| 72 | 306 (202) | 0.774 | 0.866 | 0.918 | 0.895 | 0.876 | 0.863 |

Confidence intervals and paired tests were pre-specified for 24, 48 and 72 h only (Table 2; Fig 1).

### Supplementary Table S4. Complete-case analysis at 72 h (test patients with ≥12 scored hours by 72 h; computed from the frozen test predictions)

| Model | AUROC (95% CI) |
| --- | --- |
| Snapshot | 0.877 (0.835–0.916) |
| Combined | 0.903 (0.867–0.935) |
| Trajectory | 0.922 (0.890–0.949) |

n=283 (185 with poor outcome); 23 test patients had fewer than 12 scored hours. Combined minus snapshot: 0.025 (bootstrap 95% CI 0.009–0.044), DeLong $P=0.003$.

### Supplementary Table S5. Comparison with the static model of the previous clip-based analysis (same test patients)

| Horizon | Patients in both analyses | Previous static model | Present clip model | Present snapshot model | Rank correlation, previous vs clip |
| --- | --- | --- | --- | --- | --- |
| 12 h | 114 | 0.871 | 0.868 | 0.867 | 0.87 |
| 24 h | 230 | 0.908 | 0.893 | 0.898 | 0.96 |
| 48 h | 289 | 0.910 | 0.857 | 0.873 | 0.93 |
| 72 h | 306 | 0.893 | 0.863 | 0.866 | 0.94 |

Values are AUROC. The previous model used the same clips with up to 30 windows per clip and a configuration selected on validation data; the present clip model used all accepted windows of the last 5-minute block and no selection. One additional test patient at 12, 24 and 48 h had a scored hour in the present analysis only.

### Supplementary Table S6. Standardised coefficients of the trajectory model at 72 h (refitted on development data)

| Predictor | Coefficient |
| --- | --- |
| Most recent score | 0.39 |
| Mean score | 0.39 |
| Maximum score | 0.16 |
| Minimum score | 0.35 |
| Standard deviation of score | 0.04 |
| Slope, all hours | -0.02 |
| Slope, last 24 h | 0.10 |
| Hour of minimum | -0.07 |
| Fraction of poor-leaning hours | 0.40 |
| Number of scored hours | -0.17 |
| First scored hour | 0.02 |
| Age | 0.28 |
| Male sex | -0.06 |
| Time to ROSC | 0.13 |
| Out-of-hospital arrest | 0.04 |
| Shockable rhythm | -0.50 |
| Targeted temperature 33 °C | -0.05 |
| Targeted temperature 36 °C | 0.05 |

L2-penalised logistic regression on standardised predictors (penalty 0.032); positive values favour poor outcome. ROSC, return of spontaneous circulation.

### Supplementary Table S7. Operating characteristics, calibration and Challenge score at 72 h (test, n=306; poor 202, good 104)

| Model | Sensitivity at development threshold, % (95% CI) | False-positive rate, % (95% CI) | Challenge score | Calibration intercept | Calibration slope | Brier score |
| --- | --- | --- | --- | --- | --- | --- |
| Clinical | 39.6 (32.8–46.7) | 8.7 (4.0–15.8) | 0.347 | -0.01 | 1.28 | 0.181 |
| Snapshot | 59.9 (52.8–66.7) | 5.8 (2.1–12.1) | 0.619 | 0.10 | 0.93 | 0.142 |
| Trajectory | 56.9 (49.8–63.9) | 1.9 (0.2–6.8) | 0.738 | 0.03 | 1.33 | 0.110 |
| Combined | 63.9 (56.8–70.5) | 1.9 (0.2–6.8) | 0.693 | 0.03 | 1.20 | 0.127 |
| qEEG trajectory | 63.4 (56.3–70.0) | 7.7 (3.4–14.6) | 0.569 | -0.18 | 1.32 | 0.137 |
| Clip | 55.0 (47.8–61.9) | 3.8 (1.1–9.6) | 0.619 | 0.15 | 0.91 | 0.143 |

Development thresholds were the most sensitive thresholds with a false-positive rate ≤5% in out-of-fold development predictions; the false-positive criterion of the main text (upper limit ≤10%) requires at least 36 patients with a good outcome. Confidence intervals for sensitivity and false-positive rate are exact (Clopper–Pearson). The Challenge score is the sensitivity at a false-positive rate ≤5% with thresholds set within each hospital. qEEG, quantitative electroencephalography; UBM, Universal Brain Model.

### Supplementary Table S8. Post hoc robustness analyses of the primary contrast (test set, AUROC)

| Analysis | Patients | Snapshot | Combined | Trajectory |
| --- | --- | --- | --- | --- |
| Hospital A | 67 | 0.896 | 0.937 | 0.955 |
| Hospital B | 29 | 0.831 | 0.844 | 0.818 |
| Hospital C (no development data) | 151 | 0.884 | 0.909 | 0.931 |
| Hospital D | 25 | 0.727 | 0.713 | 0.840 |
| Hospital E | 22 | 0.917 | 0.917 | 0.944 |
| Hospital F | 12 | 0.844 | 0.875 | 0.875 |
| Fixed cohort scored by 18 h, 18 h | 171 | 0.907 | 0.911 | 0.920 |
| Fixed cohort scored by 18 h, 24 h | 171 | 0.913 | 0.915 | 0.935 |
| Fixed cohort scored by 18 h, 48 h | 171 | 0.902 | 0.917 | 0.939 |
| Fixed cohort scored by 18 h, 72 h | 171 | 0.903 | 0.919 | 0.934 |
| Landmark (scored hour within 6 h before H), 24 h; combined − snapshot 0.001 (-0.011 to 0.013) | 218 | 0.899 | 0.899 | 0.916 |
| Landmark (scored hour within 6 h before H), 48 h; combined − snapshot 0.022 (0.002 to 0.043) | 244 | 0.868 | 0.890 | 0.907 |
| Landmark (scored hour within 6 h before H), 72 h; combined − snapshot 0.024 (0.001 to 0.047) | 171 | 0.882 | 0.906 | 0.924 |
| Cerebral Performance Category 3 excluded, 72 h | 298 | 0.868 | 0.897 | 0.919 |
| Without time to return of spontaneous circulation, 72 h | 306 | 0.866 | 0.893 | – |

Hospitals with 10 or fewer patients in an outcome group are shown with all outcome counts suppressed; their AUROCs rest on few patients. Primary contrast with hospitals resampled as clusters (6 test hospitals, 2,000 resamples): 95% CI 0.009 to 0.042. Brier score, combined minus snapshot at 72 h: -0.016 (-0.024 to -0.007). Most recent scored hour by 72 h: median 69 (IQR 51–72) hours with good and 67 (51–72) hours with poor outcome. Mean hourly score (logit) was 0.92 for development out-of-fold and 1.10 for test hours.
